# Out-of-Hospital Cardiac Arrest Detection Using Smartwatches: The BECA-S1 Study

**DOI:** 10.64898/2026.11.30.26369301

**Authors:** Chaimae Bouchnaf, Roelof G. Hup, Reinder Haakma, Xi Long, Rik Vullings, Hanno L. Tan

## Abstract

**Introduction:** Out-of-hospital cardiac arrest (OHCA) is a leading cause of death. Survival depends on rapid recognition and treatment. Rapid recognition is absent in unwitnessed cases (approximately one-third of cases in Europe). Smartwatches using photoplethysmography and accelerometry may enable automated detection. This study evaluated a loss-of-pulse detection algorithm on smartwatch-collected simulated OHCA-data.

**Methods:** In this prospective study, participants wore a smartwatch equipped with photoplethysmography and accelerometry for one week and underwent 25 episodes of simulated cardiac arrest (arterial occlusion). A recurrent neural network algorithm was trained and tested on 37 features extracted from photoplethysmography and accelerometry signals. Classification performance was assessed using leave-one-participant-out cross-validation, and subgroup and time-of-day effects were analyzed.

**Results:** Of the 60 included participants, 775 episodes from 55 participants were included in the analysis. The model achieved a segment-level Area Under the Receiver Operating Characteristic and Precision-Recall curve of 0.982 [0.975, 0.987] and 0.476 [0.415, 0.533], respectively. At the event level, the method yielded 0 false alarms per hour at 87.5% [82.1%, 92.1%] sensitivity and 0.0743 [0.0115, 0.660] alarms per hour at 95% sensitivity. Male sex was independently associated with lower model performance. False alarm rates also varied significantly by time of day, with the lowest rates at night and in the evening and the highest during daytime hours.

**Conclusion:** Wearable loss-of-pulse detection shows promise for real-life OHCA recognition, but larger studies with extended monitoring and spontaneously occurring cardiac arrest events are needed to establish its reliability, generalisability, and clinical utility.

## Introduction

Out-of-hospital cardiac arrest (OHCA) remains one of the leading causes of death worldwide.^1^ Despite ongoing advances in emergency cardiovascular care, OHCA remains associated with a low survival rate, with only 7.5% of cases in the European Registry of Cardiac Arrest (EuReCa) studies surviving when CPR was attempted.^2^ Approximately 343,000 cases are reported every year in the European Union.^3^ Survival largely depends on rapid initiation of the chain of survival, as every minute that treatment, such as defibrillation, is delayed, the probability of survival decreases by 6%.^4,5^ The chain of survival includes timely recognition of cardiac arrest, activation of the emergency medical services (EMS), early cardiopulmonary resuscitation and defibrillation, and advanced life support.^1,4,6,7^

In Europe, approximately one-third of OHCA cases are unwitnessed.^8^ In these cases, recognition of cardiac arrest and initiation of the chain of survival is often delayed. Novel strategies for the automatic recognition of cardiac arrest could therefore help reduce treatment delays and improve patient outcomes.^7,9,10^ Such strategies would need to operate continuously and independently of bystanders, as no one is present to recognize the arrest and call for help. The widespread adoption of wearable technologies offers new opportunities for continuous cardiac monitoring outside the clinical setting. Modern smartwatches are equipped with photoplethysmography (PPG) sensors capable of continuously monitoring peripheral blood volume pulsations, while integrated accelerometers provide information on body movement or lack thereof, potentially enabling automated cardiac arrest detection.

Although several studies have clinically investigated the detection of induced loss of pulse with such wearables, prior work was conducted either in hospital,^11–14^ in a laboratory,^14^ or in a combination of in hospital and out of hospital conditions without induced pulselessness in daily life.^15,16^ Evidence from repeated, prospectively collected measurements of induced loss of pulse during unsupervised use in daily life remains scarce. This highlights the need for reliable, unobtrusive methods capable of detecting OHCA when no witness is present. The BECA (BEating Cardiac Arrest) project therefore aims to develop a smartwatch that effectively acts as a virtual witness, autonomously detecting OHCA and alerting emergency medical services (EMS) and first responders.^17^ In this study, we developed a loss-of-pulse detection algorithm based on out-of-hospital smartwatch data, in which OHCA was simulated by upper-extremity arterial occlusions and motionlessness. This approach enables evaluation of smartwatch-based cardiac arrest detection under realistic, unsupervised conditions, providing insight into algorithm performance outside a controlled clinical environment. Ultimately, this study aims to contribute to the development of reliable wearable technology that facilitates earlier recognition of cardiac arrest, accelerates activation of the chain of survival, and reduces delays in emergency response.

## Methods

### Data acquisition

This prospective observational study recruited participants between February 2025 and July 2025. Participants were eligible if they were aged ≥18 years and able to independently attend the Amsterdam UMC outpatient clinic for study participation. Participants were excluded if they had a tattoo or dermatological condition affecting the left wrist, where the wearable device was positioned, or if they had Raynaud’s syndrome or another peripheral vasospastic disorder, due to the potential effects of these conditions on peripheral perfusion and wrist-PPG signal quality.

Participants wore the Philips PDL watch (Philips, The Netherlands) for one week and were instructed to perform 25 upper-extremity arterial occlusion episodes, distributed across the week and performed at participant-selected time points to capture recordings under a range of physiological conditions. For each episode, participants were instructed to sit comfortably, with the measured arm supported at heart level, and to refrain from speaking or unnecessary movements. A manual sphygmomanometer with an upper-arm cuff was inflated to 200-220 mmHg, depending on known hypertension, and pressure was maintained for 20 seconds before rapid deflation. This standardized setup was intended to mimic two relevant characteristics of OHCA episodes: loss of peripheral pulse and absence of movement. Participants recorded the start and end time of each occlusion in a study logbook to facilitate annotation of the recordings.

Participants were excluded if they had recorded fewer than 20 successful occlusions, i.e., occlusions where the target pressure was maintained for the full duration of 20 seconds. Recruitment continued until 60 participants meeting all criteria were included.

### Data annotation and filtering

The episodes were independently annotated by two researchers with experience in loss of pulse annotations in PPG. Participant-indicated occlusions defined 10-minute search windows around these timestamps. For each loss of pulse, the onset and end were annotated. No annotation was made if a pulse was present or no signal was available. After independent annotation, inter-annotator differences were adjudicated by consensus-seeking. We calculated Gwet’s AC1 and Cohen’s kappa to measure inter-annotator agreement, supplemented by median Intersection over Union (IoU) for annotation overlap measurement.

After annotation, the data were segmented and filtered by a rule-based procedure. First, stretches where participants indicated an occlusion but the annotators could not identify one were discarded, with a 15-minute buffer applied on either side, as a conservative measure to exclude periods of ambiguity. Second, 15 minutes of post-occlusion data were discarded for each occlusion, to allow sufficient time for cardiopulmonary recovery and for participant behaviour to return to typical daily-life conditions. Third, any occlusion with less than 60 seconds of pre-occlusion data was discarded, to provide the detection algorithm with an adequate run-up period over which to contrast normal physiological data with loss of pulse. Fourth, any occlusion shorter than 10 seconds was discarded, as the detection algorithm requires a sufficient duration to reliably detect loss of pulse. After this filtering procedure, any participant with fewer than 5 remaining occlusions was excluded, as an insufficient number of events per participant would render the statistical analysis unstable.

### Data preprocessing and model development

We adopted our OHCA detection pipeline from our earlier work for the BECA-S2 and BECA-S6 studies.^16^ Raw PPG signals were first normalized based on LED power and sensor gain, after which their pulsatile and baseline components were separated using two 3rd-order Butterworth filters with a shared cutoff frequency of 0.5 Hz: a low-pass filter to extract the baseline component, and a high-pass filter to extract the pulsatile component. The gravitational component from the accelerometry signals was removed using the same high-pass filter design. Based on these signals, 37 features were calculated, such as sliding-window Hjorth parameters, zero-crossing rate, peak-to-peak amplitude differences, signal-to-noise ratio, and accelerometry magnitude. Features were then segmented into 1-second (32-sample) segments. All features were then z-score normalized with a causal exponential moving average of each participant’s mean and variances.

As the OHCA classification model, we used a recurrent neural network classifier consisting of a causal convolutional encoder with dropout, an LSTM layer, followed by a fully connected layer. The model was optimized with the Adam optimizer at a learning rate of 0.001 on Tversky loss and regularized by a smoothness penalty that penalized squared logit differences between consecutive non-occlusion segments. Occlusion segments were excluded from this penalty, as accumulating evidence over time should be allowed to raise the logit rather than being smoothed out. The model was fed with batches of 32 arbitrary-length (30-60 seconds) pieces of signal and features, where half of the batch was guaranteed to contain occlusion-positive segments. Online amplitude jittering of ±5% was applied. The hyperparameters to be set were model width (small, base, large), the encoder dropout, the Tversky loss parameters, and the smoothness penalty weight. A debouncing mechanism was added to enforce a minimum number of consecutive positive segment classifications before an alarm was raised, suppressing isolated false positive segments and stabilizing the alarm decision. For further details, we refer to our previous work.^16^

### Cross-validation

The model performance was assessed using leave-one-participant-out cross-validation (LOPO-CV) across all eligible participants. In each fold, one participant was held out for testing, and the remaining participants were split into training and validation sets, with 15% allocated to validation. An inner nested search selected the model hyperparameters by successive-halving on the Area Under the Precision-Recall curve (PR-AUC), starting with 27 Latin-Hypercube-sampled candidates at 1 epoch, 9 candidates at 3 epochs, and 3 finalists trained fully with early stopping on the validation loss, of which the finalist with the highest validation PR-AUC was selected.

### Segment-level evaluation

At evaluation time, the selected model yielded classifications for each 1-second segment on the test participant, from which Receiver Operating Characteristic (ROC) and PR curves were inferred by threshold-sweeping. The curves for each fold were interpolated on a shared 500-point grid before macro-averaging across all test participants. 95% confidence intervals were inferred by participant-cluster bootstrap with 2,000 replicates. Area Under the ROC curve (AUC-ROC) and PR-AUC were calculated using the same macro-averaging and bootstrapping procedure. Unless otherwise specified, values in square brackets denote the 95% confidence intervals.

### Subgroup analysis

We examined whether per-participant PR-AUC differed by sex, age, BMI, Fitzpatrick skin tone, or wrist circumference. Because PR-AUC is bounded between 0% and 100%, we used fractional-logit regression (binomial family, logit link) with all five characteristics entered simultaneously. Effects are reported as average marginal effects: the average change in PR-AUC, in percentage points, for males versus females and per decade of age, per kg/m² of BMI, per skin-tone category, and per cm of wrist circumference. Confidence intervals and two-sided p-values were obtained by participant-cluster bootstrap, with Bonferroni correction for the five comparisons (α=0.05). Collinearity was assessed with generalized variance inflation factors, with values below 5 considered acceptable.^18^

### Event-level evaluation

We also tested event-level performance. An event-level alarm was defined as a sequence of segment-level positives and was considered a true positive whenever its onset fell within a detection window spanning 10 seconds before to 30 seconds after occlusion onset, reflecting that a device alarms on events rather than individual segments.

Given the limited duration of the occlusions and the longer expected durations of real-life cardiac arrest, we considered the occlusions as right-censored approximations of cardiac arrest. As debouncing depends on the event duration, we used two methods of debouncing-length selection and evaluation to deal with the censoring.

In the censoring-naive method, we considered occlusions shorter than the debounce length to be a miss. This biases debounce-length selection toward shorter values to avoid misses and biases performance evaluation by disregarding whether such occlusions could have been detected had they lasted longer. Debounce-length candidates were excluded only if none of the events had enough post-onset recording to determine whether that length would have been reached. A participant-cluster bootstrap (1,000 replicates) was used to recompute sensitivity. The per-fold debounce length was chosen to minimize the resulting 97.5th-percentile upper bound on false alarm rate (FAR) at 80% sensitivity.

The censoring-naive method explicitly does not give any credit for occlusions that could have been detected if they were not shorter than the selected debounce length. As this is a protocol limitation that would present itself in OHCA, we corrected for this in our censoring-corrected method, where we treated each occlusion event’s above-threshold run length as a time-to-event outcome rather than a binary hit-or-miss outcome. This run length is the duration for which the classifier’s score remained continuously above the detection threshold following the event’s onset. Events whose score never crossed the threshold were treated as false negatives, and events still above the threshold when the recording ended were right-censored. A Kaplan–Meier estimator, fitted separately at each threshold, then gave the probability that an event was both detected and its above-threshold run persisted at least a given debounce length; this probability was used directly as event-level sensitivity. The per-fold debounce length was selected using the same criteria described above, applied to this Kaplan-Meier sensitivity instead of the binary hit/miss count.

Based on the selected per-fold debounce lengths, we constructed the Free-response Receiver Operating Characteristic (FROC) curves using macro-averaging and cluster-bootstrapping across participants. For each fold, the held-out test participant’s sensitivity was computed at the fold’s selected debounce length using the same scoring rule as the corresponding selection method: the censoring-naive method continued to score an occlusion shorter than the debounce length as a miss, while the censoring-corrected method continued to use the Kaplan–Meier survival estimate described above, now evaluated at the fixed selected debounce length. The FAR was calculated directly from the data for both methods.

Furthermore, using the same censoring-corrected Kaplan-Meier approach, we estimated the achievable FAR at fixed sensitivity targets (60%, 80%, 95%) across candidate debounce lengths, macro-averaged with the same participant-cluster bootstrap. Unlike the FROC construction mentioned above, this analysis applies one shared debounce length to all folds, over a fold support that shrinks as debounce length increases.

### Effect of time of day

Lastly, we analyzed the effect of time of day on classification performance, as sleeping introduces fewer motion artifacts due to less activity and induces distal vasodilation, leading to better PPG signal quality.^19,20^ Furthermore, the associated supine position removes hydrostatic venous pooling, leading to increased PPG amplitude.^19^ We analyzed the effect using the censoring-naive estimates of the FAR at 60%, 80%, and 95% sensitivity, with timestamps corrected for timezone and daylight saving time. False alarms were binned both hourly and into six-hour blocks: night (00:00–06:00), morning (06:00–12:00), afternoon (12:00–18:00), and evening (18:00–24:00). The hourly bins served as a purely descriptive reference and were not modeled: for each hour, we computed each participant’s empirical FAR (count divided by monitored time) and macro-averaged these across participants, with 95% confidence intervals from a participant-cluster bootstrap (2,000 replicates).

Formal hypothesis testing was restricted to the six-hour blocks. For each sensitivity operating point, we fitted a separate generalized estimating equations (GEE) model with a Poisson distribution, log link, and exchangeable working correlation (assuming equal correlation between any two measurements from the same participant) to account for repeated measurements within participants. Time-of-day block was included as a sum-coded categorical predictor. Before pairwise comparisons, we tested the overall effect of time-of-day block using a joint Wald test on the block coefficients of this model (χ² test, 3 degrees of freedom, testing all block terms simultaneously against zero), performed once per sensitivity operating point. All six pairwise block comparisons were obtained as linear contrasts of the model coefficients, yielding the log incidence rate ratio (IRR) for each pair. Statistical significance was assessed using two-sided Wald t-tests, with standard errors from a bias-reduced (Mancl–DeRouen) cluster-robust sandwich covariance matrix. Within each operating point, the six resulting p-values were Bonferroni-corrected for multiple comparisons and tested with α = 0.05.

## Results

### Analysis dataset

The study initially recruited 104 participants. After applying the predefined exclusion criteria, 44 participants were excluded, resulting in a pre-screened population of 60 participants, providing 1,687 timestamps for occlusions. The two annotators showed substantial agreement, with Gwet’s AC1 = 0.952 (Cohen’s κ = 0.937) and a median IoU of 0.931 for jointly flagged episodes. Adjudication yielded 1,138 annotated events; 116 participant-indicated occlusions were discarded due to no visible loss of pulse, and 429 were discarded due to no signal at the participant-indicated timestamp. After filtering, 775 episodes from 55 participants were used as the analysis dataset. In total, 6896 hours of data were captured, of which 3.63 hours occlusion data. An overview of the recruitment process is provided in the population flowchart in Figure 1. The analysis population characteristics are provided in Table 1.

**Figure 1:**
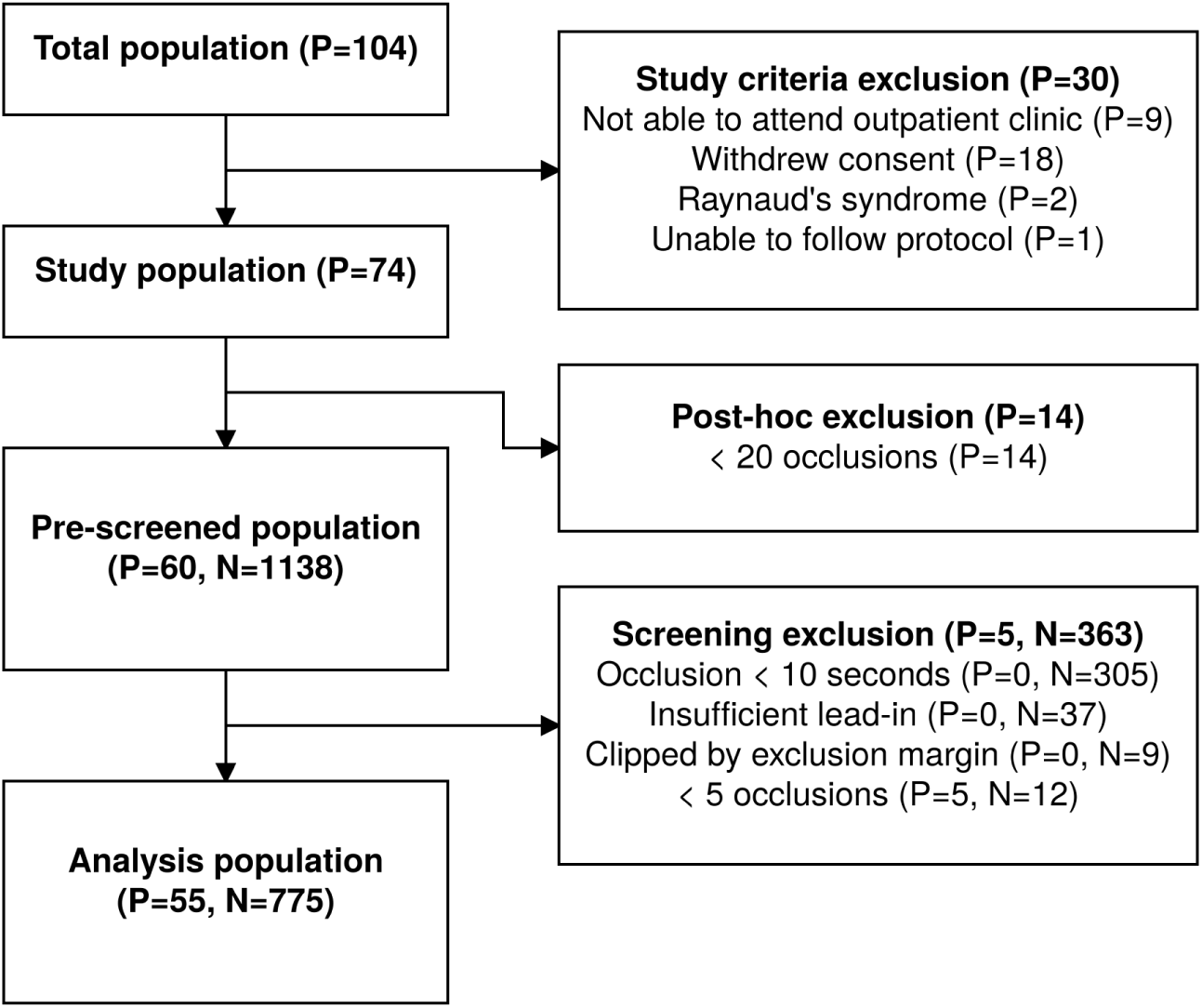
Population flowchart for the BECA-S1 study. *P* indicates the number of participants, *N* indicates the number of annotated occlusions.

**Table 1:** Grouped participant characteristics for the analysis population. Skin tone is reported using the Fitzpatrick scale (I-VI, VI was not observed). BMI was calculated as weight (kg) / height (m)^2^ and categorized using WHO BMI categories.

| **Characteristic** | **Category** | **n (%) / Median (IQR)** |
|---|---|---|
| **Sex** | Male | 45 (81.8%) |
|  | Female | 10 (18.2%) |
| **Age, years** | < 30 | 8 (14.5%) |
|  | 30–39 | 7 (12.7%) |
|  | 40–49 | 12 (21.8%) |
|  | 50–59 | 14 (25.5%) |
|  | ≥ 60 | 14 (25.5%) |
|  | *Median (IQR)* | *51 (39–60)* |
| **Skin tone (Fitzpatrick)** | I | 3 (5.5%) |
|  | II | 20 (36.4%) |
|  | III | 15 (27.3%) |
|  | IV | 13 (23.6%) |
|  | V | 4 (7.3%) |
| **BMI (kg/m<sup>2</sup>)** | Underweight (< 18.5) | 0 (0.0%) |
|  | Normal (18.5–24.9) | 24 (43.6%) |
|  | Overweight (25–29.9) | 18 (32.7%) |
|  | Obese (≥ 30) | 13 (23.6%) |
|  | *Median (IQR)* | *25.2 (23.6–29.4)* |
| **Wrist circumference (cm)** | < 17.0 | 7 (12.7%) |
|  | 17.0–18.4 | 33 (60.0%) |
|  | ≥ 18.5 | 15 (27.3%) |
|  | *Median (IQR)* | *17.5 (17–18.5)* |

### Segment-level classification performance

Across all 55 eligible participants who were evaluated via leave-one-participant-out cross-validation, the model achieved a macro-averaged segment-level AUC-ROC of 0.982 [0.975, 0.987] and PR-AUC of 0.476 [0.415, 0.533]. The comparatively narrow AUC-ROC interval (width 0.012) indicates highly consistent ranking performance across participants, whereas the substantially wider PR-AUC interval (width 0.118) reflects considerable inter-participant variability. Occlusion-positive segments constituted only 0.053% of all monitored seconds (approximately 1 in 1,902). Against this random-classifier baseline, the observed PR-AUC represents roughly a 900-fold improvement over chance. The associated ROC and PR curves are shown in Figure 2A and 2B, respectively.

**Figure 2:**
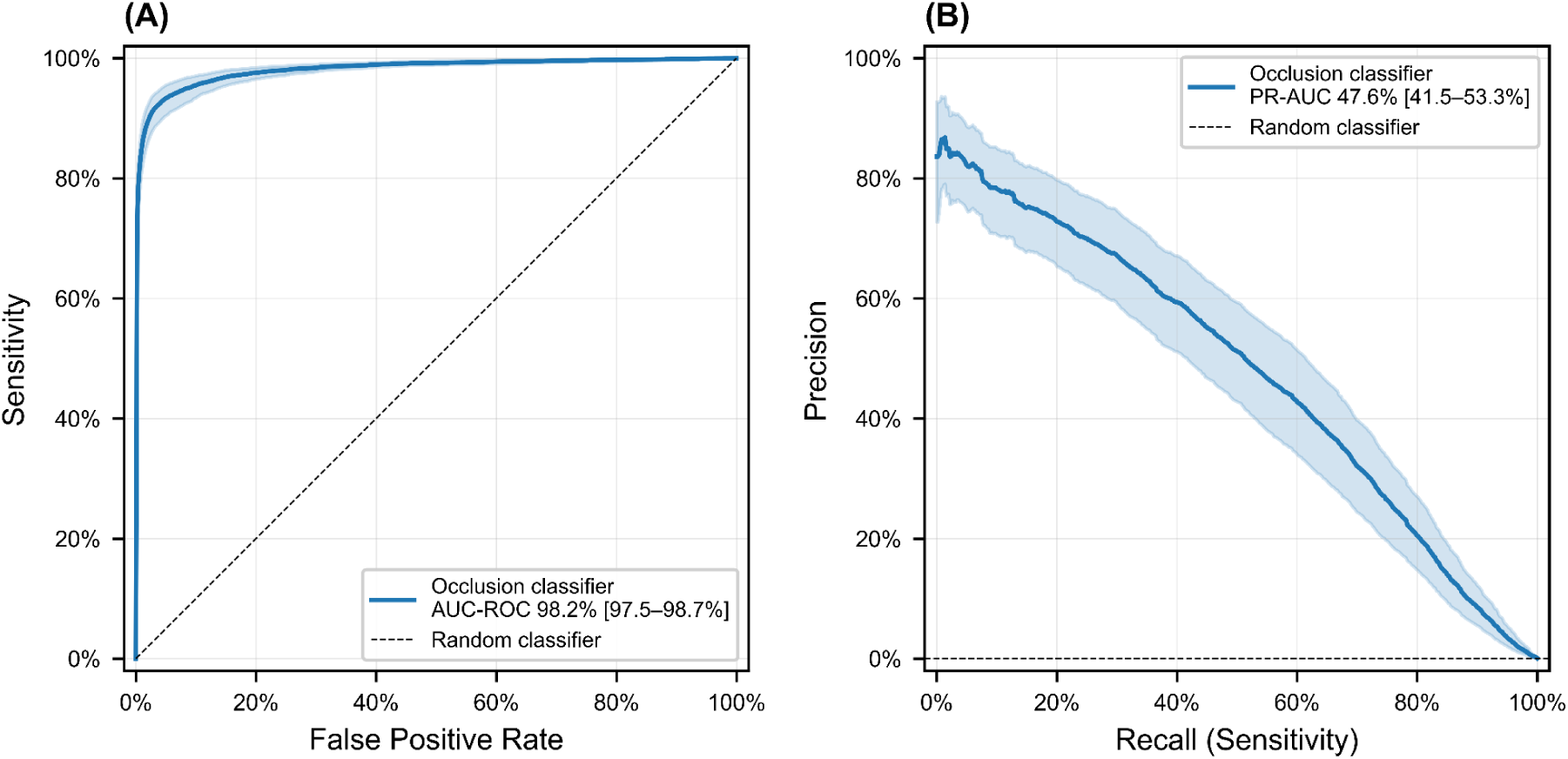
Segment-level performance of the classification algorithm, provided with 95% participant-cluster bootstrap CI bands. (A) The segment-level Receiver Operating Characteristics curves for the presented classifier and a random classifier. (B) The segment-level Precision-Recall curves for the presented classifier and a random classifier.

### Subgroup analysis

The average marginal effects for all five tested characteristics are shown in Figure 3. Male sex was associated with lower PR-AUC (average marginal effect −23.29 [−36.08, −6.39] percentage points) and survived Bonferroni correction for the five simultaneously tested predictors (raw p=0.006, corrected p=0.030). Other characteristics did not reach significance (age, BMI, skin tone, wrist circumference: corrected p=1.00). Generalized variance inflation factors were low throughout (1.05–2.13), indicating that this result is not an artifact of collinearity among predictors. All effects and diagnostics are provided in Appendix A.

**Figure 3:**
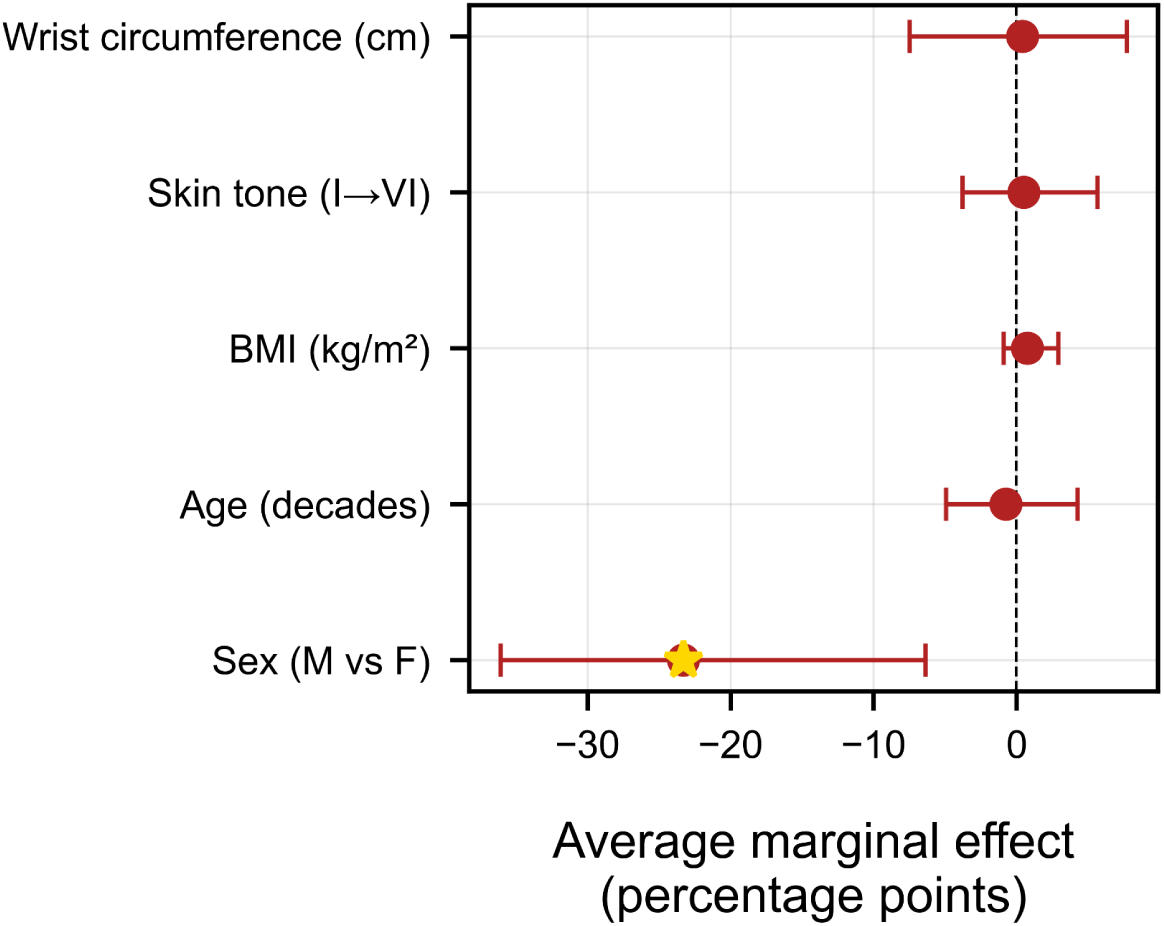
The average marginal effects (percentage points) for five participant characteristics, including 95% participant-cluster bootstrap CIs. A star (★) indicates a statistically significant effect after Bonferroni correction.

### Event-level classification performance

Considering the event-level performance, the censoring-naive debounce length selection and performance evaluation method yielded a false alarm rate of 0.0382 [0.0236, 0.0629], 0.196 [0.129, 0.396], and 2.71 [1.00, 8.18] alarms/hour at the 60%, 80%, and 95% sensitivity operating points, respectively. The censoring-corrected method achieved a FAR of exactly 0 alarms/hour at the 60% and 80% operating points (95% CI upper bound 0 in both cases), and 0.0743 [0.0115, 0.660] alarms/hour at 95% sensitivity, the latter operating point yielding a roughly 36-fold difference between the two methods. For both methods, non-zero sensitivity was achieved at a FAR of 0 alarms/hour: 28.6% [21.6%, 36.1%] for the censoring-naive method, and 87.5% [82.1%, 92.1%] for the censoring-corrected method. The corresponding FROC curves are shown in Figure 4A. Tabular data of the FROC is provided in Appendix B.

**Figure 4:**
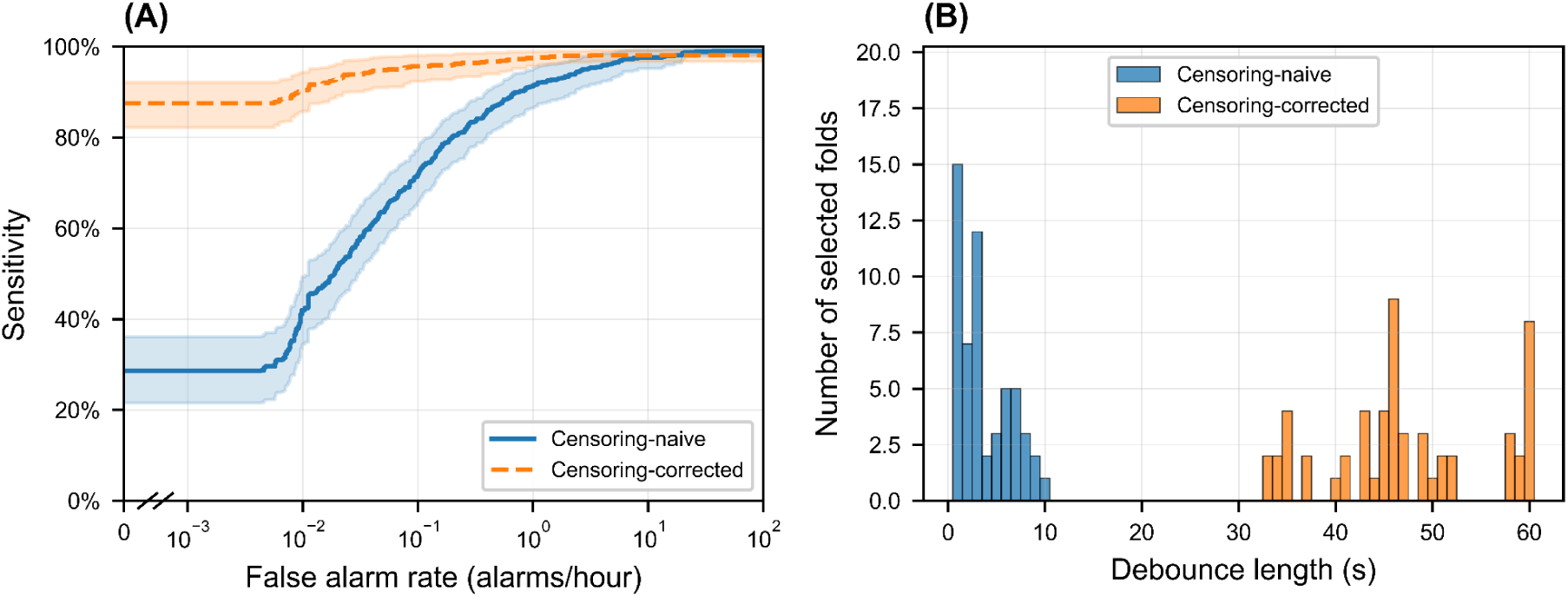
(A) The event-level Free-response Receiver Operating Characteristic curves for the presented classifier. Both the censoring-naive estimate and the censoring-corrected curves are shown. (B) Occurrence of selected debounce lengths across folds for the censoring-naive estimate and censoring-corrected estimate.

The large discrepancy in performance estimates between both evaluation methods traces directly to the per-fold debounce lengths selected under each method, as displayed in Figure 4B. While the censoring-naive method selected short debounce lengths (median 3 seconds, IQR 1-6), showing degeneracy, the censoring-corrected method selected substantially longer debounce lengths (median 46 seconds, IQR 43-52).

This debounce-length sensitivity was assessed directly, as shown in Figure 5 and Appendix C. The FAR decreases steeply with debounce length at all sensitivity operating points over roughly the first 20 seconds, reaching zero at 15 seconds for the 60% target; the 80% and 95% targets approach but do not reach zero within the evaluated 1–60 second range. All 55 folds contributed at least one event up to 22 seconds; from 23 seconds onward, fold support declined progressively (fewer than 30 folds from 33 seconds onward), and the 95%-sensitivity estimate became non-monotonic and unstable in the tail. This is consistent with the selection results above: the censoring-naive method’s short debounces fall in the steepest part of the curve, where small changes in debounce length translate into large FAR differences, whereas the censoring-corrected method’s longer debounces sit in the flatter but more thinly-supported region.

**Figure 5:**
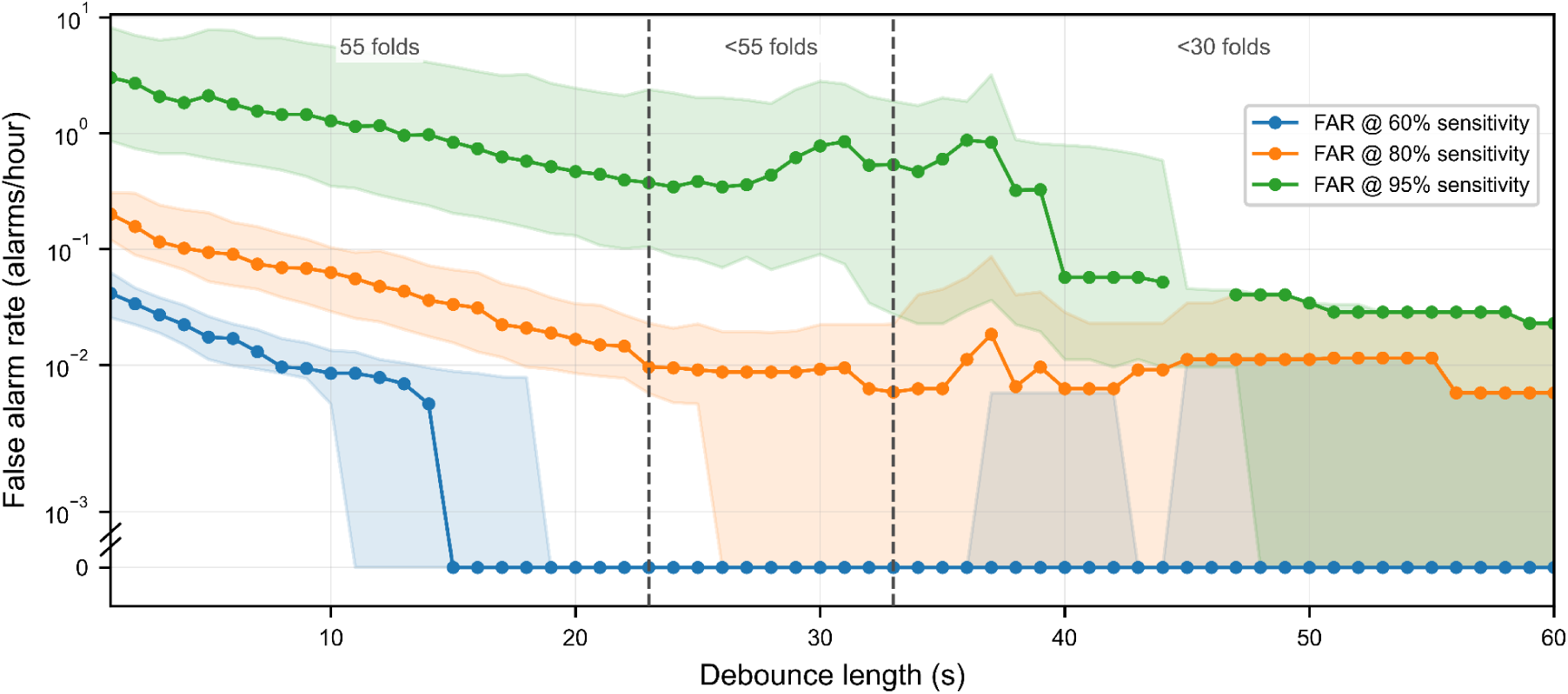
False alarm rate as a function of debounce length at several fixed sensitivity operating points, with 95% participant-cluster bootstrap CI bands. Kaplan-Meier estimation with right-censoring episodes with insufficient post-onset data was applied to visualize the theoretical benefits of longer debounce lengths. The debounce lengths with reduced amount of contributing folds are indicated with black vertical dashed lines. At 45–46 s the remaining folds do not reach 95% sensitivity on average; the curve is undefined there.

### Effect of time of day

Hourly macro-averaged false alarm rates are shown in Figure 6, as well as the GEE model-inferred 6-hour block estimates. After testing each sensitivity operating point with pairwise comparisons between the four time-of-day blocks, we found that the FAR varied significantly by time of day at all three sensitivity targets (omnibus GEE Wald test: χ²(3) = 30.5, p < 0.001 at 60%; χ²(3) = 74.2, p < 0.001 at 80%; χ²(3) = 46.9, p < 0.001 at 95%).

**Figure 6:**
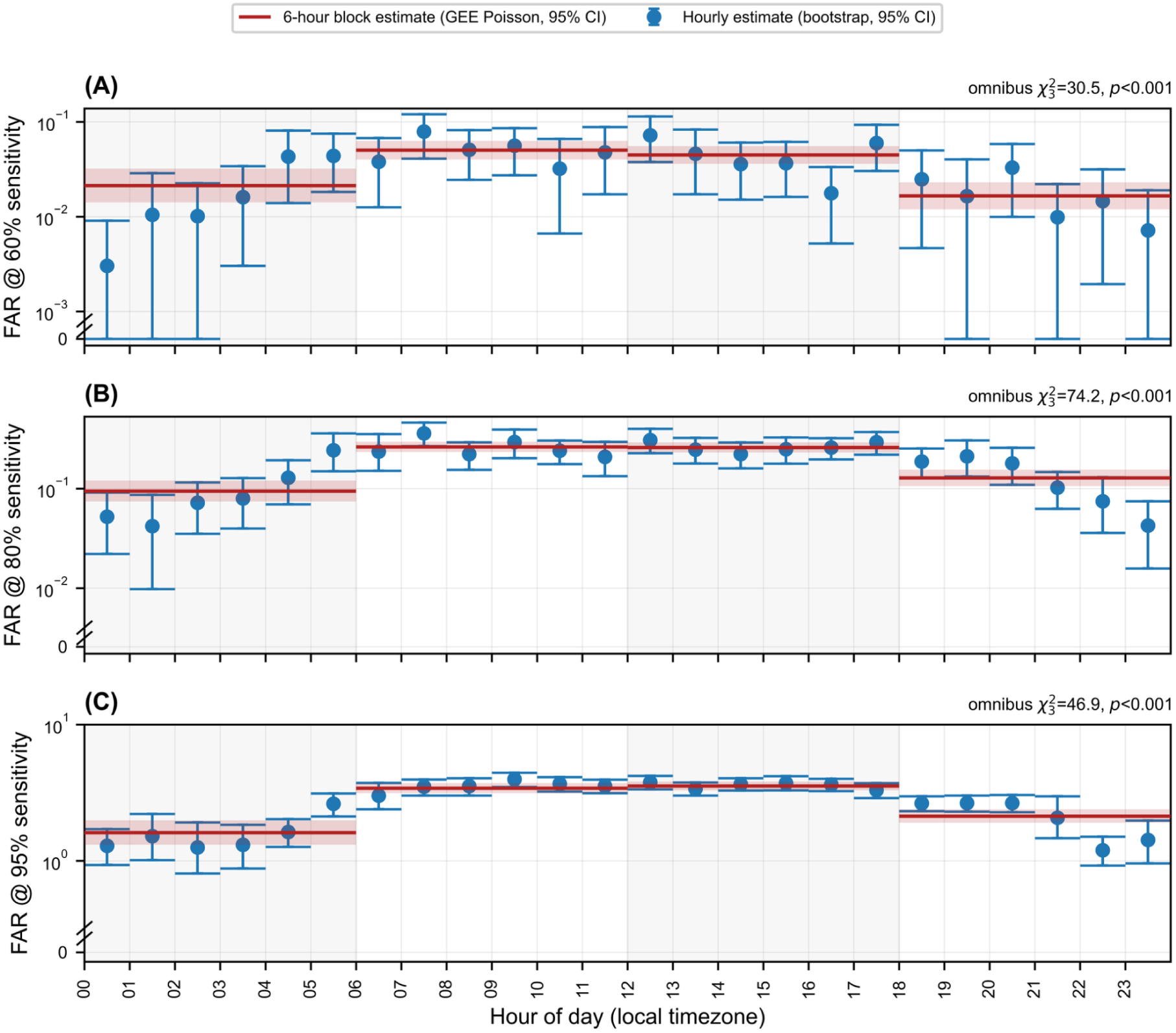
False alarm rate by hour of day with 95% participant-cluster bootstrap CI, and by GEE-estimated 6-hour block with 95% CI bands, at 60% (A), 80% (B), and 95% (C) sensitivity operating points.

FAR was lowest at night (00:00–06:00) and in the evening (18:00–24:00), and highest in the morning and afternoon. At all three sensitivity targets, night differed significantly from morning and afternoon (IRR 0.360–0.476, all corrected p < 0.05), and morning and afternoon also had significantly higher false alarm rates than evening (IRR 1.60–3.03, all corrected p < 0.05). Night and evening did not differ significantly at any sensitivity target; morning and afternoon did not differ significantly at any target. Taken together, false alarms concentrated in the active daytime hours and were rarest at night and in the evening. The full pairwise contrast data can be found in Appendix D.

## Discussion

In this study, we evaluated wearable-based OHCA detection under unsupervised, daily-life conditions, through week-long continuous sensor measurements and repeated arterial occlusions. With a strong segment-level discriminative ability indicated by a PR-AUC of 0.476 [0.415, 0.533], an AUC-ROC of 0.982 [0.975, 0.987], and an event-level FAR of 1.78 [0.276, 15.9] alarms per user-day at 95% sensitivity, and 0 false alarms at 87.5% [82.1%, 92.1%] sensitivity, we demonstrated the technology’s potential for cardiac arrest detection in an out-of-hospital context.

Several studies have assessed algorithm performance and false-positive rates of wearable OHCA detection technology. For example, the DETECT consortium operates in the high-sensitivity regime (92%-100%), associated with high false alarm rates of 0.14-6.3 alarms per day, which are similar to our censoring-corrected findings in the same operating regime.^11–13^ However, these results are based on in-hospital studies, in which loss of pulse detection arguably poses less of a challenge due to better participant compliance. Participants are more likely to remain still, refrain from speaking and follow study procedures, including maintaining sufficient cuff pressure, resulting in fewer motion-induced signal artifacts. This limits the generalisability of these results to real-world OHCA detection. Khalili et al. conducted studies under free-living human activity, yielding wrist-measurement performance of 52 false alarms per user-day at 43.8% sensitivity.^14^ Google Research’s results strictly improve upon that, achieving 0.00366 false alarms per user-day, although sensitivity remains modest at 67.23%.^15^

To our knowledge, no consensus exists on what constitutes a reasonable operating point for performance in smartwatch-based OHCA detection systems. However, it is clear that high false alarm rates presented in many of the earlier discussed works are associated with alarm fatigue and, in particular, overburdening EMS, especially when smartwatch-detected alarms are automatically sent to EMS dispatch centers. This would prevent large-scale deployment of smartwatch-based OHCA detection. To avoid this, lower false alarm rates are essential, even if traded for lower sensitivity. Google Research has shown that choosing a low sensitivity operating point leads to a more acceptable FAR.^15^ Considering our results, the censoring-corrected FROC curve reaches a sensitivity of 87.5% [82.1%, 92.1%] at a false alarm rate of zero, which confirms that lowering the sensitivity operating point can drive FAR down to a more acceptable level. Wide-scale roll-out of such a technology would therefore likely benefit from choosing lower sensitivity operating points.

In this study, we also introduced novel evaluation methodology to deal with the limited duration of the arterial occlusions that model OHCA episodes. Given the tendency of the censoring-naive evaluation method to score any occlusion shorter than the debounce length as a miss, regardless of detection performance, we believe that considering an ongoing occlusion at the time of protocol-mandated cuff release to be right-censored is more appropriate and principled. This is particularly evident in the selected per-fold debounce lengths, as shown in Figure 4B, confirming that the censoring-naive method shows degeneracy by selecting unreasonably low debounce lengths, while the censoring-corrected method actively uses the debounce mechanism to improve detection performance substantially. When combined with corrected evaluation on the test participants, this results in a major gap in performance, e.g., 2.71 [1.00, 8.18] vs. 0.0743 [0.0115, 0.660] alarms/hour at 95% sensitivity, respectively.

Nevertheless, the achievable debounce length is bounded by the occlusion protocol itself. The Kaplan-Meier estimator cannot provide estimates for debounce lengths longer than those observed, as no longer occlusions occurred, leaving it unresolved whether longer debouncing would further reduce the FAR. However, the downward FAR trends in Figure 5 suggest that this limitation might indicate that additional detection performance remains unexploited. We recommend that future studies use protocols that approximate OHCA with longer loss-of-pulse events, similar to Google Research’s two-minute occlusion protocol,^15^ so that better estimates of performance can be made at longer debounce lengths.

Further improvements in detection performance may be achievable. A recent study suggests that finger ring and earlobe PPG measurements yield a 3.2 and 6.3 times higher signal-to-noise ratio compared to wrist measurements.^21^ Khalili et al. confirmed the downstream benefits in OHCA detection by showing that performance at the finger base (42 false alarms per user-day at 87.6% sensitivity) strictly improves upon the earlier mentioned wrist-measurement results (52 false alarms per user-day at 43.8% sensitivity).^14^ Future studies should investigate whether the current state-of-the-art performance can be exceeded by changing measurement site, e.g., by using the Oura Ring or Samsung Galaxy Ring.

Besides choosing lower sensitivity operating points and longer debounce lengths, we recommend adopting a grace period mechanism, giving the user some time to cancel false alarms before alerting the EMS. Our previous study on the effects of such a grace period shows that a 20-second grace period could lead to a 99.6% reduction in FAR at the cost of longer collapse-to-treatment time.^22^ Additionally, a targeted roll-out to higher-risk subgroups instead of the general population may enhance the net health-economic benefits, as high-prevalence situations yield more true OHCA cases at the same FAR.

An interesting finding was the variation in false alarm rates throughout the day. Rates were lowest during the evening and night, and highest during the morning and afternoon. Earlier, we reasoned that PPG signal quality and amplitude are affected by sleep, which may reduce the false alarm rates during evening and nighttime hours. Another hypothesis would be that fewer arterial occlusion episodes were performed during the evening and night in this study, which might have biased the detection model to generate fewer nighttime alarms. This may have influenced the observed false alarm rates and represents a potential study protocol artifact. However, no time-of-day information was explicitly passed on to the detection model, making this hypothesis less likely. Future research should investigate which factors contribute to the higher false alarm rates during the morning and afternoon, and whether incorporating time of day into the detection methodology could improve the performance of wearable-based OHCA detection.

Considering the effects of the tested subgroups, we conclude that only sex may be associated with a statistically significant difference in detection performance, whereas in another study it was considered insignificant.^23^ Males had substantially lower PR-AUC than females (adjusted difference −23.3 [-36.1, -6.4] percentage points). The underlying mechanism is unclear, but several factors may contribute, including differences in wrist anatomy, skin and tissue characteristics, arm hair, and movement patterns between males and females. Further research is needed to determine whether these factors influence wearable-based OHCA detection. In contrast, age, BMI, skin tone, and wrist circumference did not significantly affect detection performance, suggesting relatively consistent performance across these characteristics and supporting the generalizability of the approach to different subgroups.

### Limitations

While this study provides valuable insights into the performance of wearable-based loss-of-pulse detection, several important limitations should be considered. The first limitation is the relatively small cohort size, which may limit the generalisability of our findings to a broader population.

Another limitation is that our blood pressure cuff-based arterial occlusion model simulates peripheral pulse loss but does not fully capture spontaneous OHCA. For example, inflation of a sphygmomanometer leads to an increase in mean arterial pressure in the arm,^24^ which affects the baseline of the PPG differently than spontaneous OHCA does. The occlusion model also does not fully reproduce features of spontaneous OHCA, including loss of consciousness, apnoea or agonal breathing, and the progressive haemodynamic and metabolic derangements associated with circulatory arrest, such as catecholamine release and systemic acidosis.^25–27^ In addition, our protocol introduces study-specific patterns that are not present during actual OHCA, such as sitting down, applying the cuff, and gradually inducing arterial occlusion. These factors may introduce signal characteristics that are specific to the experimental setting. Therefore, validation using real-world OHCA data remains necessary to determine whether our findings translate to actual cardiac arrest events.

Furthermore, nighttime occlusions were not specifically encouraged, which may have limited the number of nighttime measurements and influenced the observed time-of-day pattern in false-alarm rates. Future studies should aim for a more balanced distribution of measurements across the 24-hour period.

Lastly, as stated before, the limited duration of the arterial occlusions led to suboptimal evaluation of the effects of debouncing, and hence evaluation of the overall performance. While the Kaplan-Meier estimator allowed us to partly circumvent this limitation, performance estimations at longer debounce lengths would benefit from future studies using protocols that approximate OHCA with longer loss-of-pulse events.

## Conclusion

Overall, this study suggests that wearable-based loss-of-pulse detection is a realistic approach for OHCA detection under unsupervised, real-life conditions. Our model achieved a segment-level PR-AUC of 0.476 [0.415, 0.533], an event-level false alarm rate of 0.0743 [0.0115, 0.660] alarms/hour at 95% sensitivity, and an event-level sensitivity of 87.5% [82.1%, 92.1%] at 0 false alarms per hour. False alarm rates varied throughout the day, with lower rates during the evening and night, potentially due to reduced physical activity, which may result in higher-quality and more stationary PPG signals. Sex may also be associated with a substantial decrease in performance in males.

However, further research is needed to determine whether these results translate to the detection of spontaneous OHCA. Larger studies with extended real-life monitoring and, ultimately, data from actual OHCA events will be essential to establish the reliability, generalisability, and clinical utility of wearable-based OHCA detection.

## Ethics declaration

This study was performed in compliance with relevant laws and institutional guidelines, including the Declaration of Helsinki. Approval of the study was obtained from the Medical Ethics Review Committee (METC) of Amsterdam UMC (2023.1033 - NL85389.018). All participants received verbal and written information regarding the study procedures before enrolment. Written informed consent was obtained from each participant prior to study inclusion.

## CRediT authorship contribution statement

**Chaimae Bouchnaf:** Writing – original draft, Supervision, Visualization, Conceptualization, Methodology, Validation, Formal analysis, Investigation, Data curation. **Roelof G. Hup:** Writing – original draft, Visualization, Conceptualization, Methodology, Software, Validation, Formal analysis, Investigation, Data curation. **Reinder Haakma:** Writing – review & editing, Conceptualization, Resources & Funding acquisition. **Xi Long:** Writing – review & editing, Supervision, Methodology. **Rik Vullings:** Writing – review & editing, Supervision, Methodology, Funding acquisition, Conceptualization. **Hanno L. Tan:** Writing – review & editing, Supervision, Project administration, Funding acquisition, Conceptualization, Methodology, Resources.

## Data availability statement

The data underlying this article cannot be fully shared publicly, as not all participants consented to the use of their data for future research and further sharing is subject to the General Data Protection Regulation (GDPR). Data from consenting participants are available upon reasonable request to any of the authors, accompanied by a project proposal within the field of cardiology. A data-sharing agreement may be required, and requests will be evaluated in accordance with applicable GDPR requirements. The code for this study is available at https://github.com/gerbenhup/cardiac-arrest-detection.

## Acknowledgments

During the preparation of this manuscript, the authors used Anthropic Claude to assist with code development and to support editing and refinement of the written text. All AI-generated output was reviewed, verified, and edited by the authors, who take full responsibility for the content, accuracy, and integrity of the manuscript.

