## Appendix A for "Out-of-Hospital Cardiac Arrest Detection Using Smartwatches: The BECA-S1 Study"

### Appendix A: Average marginal effects and collinearity diagnostics for characteristics

| Predictor | Average marginal effect, pp (mean [95% CI]) | p (raw) | p (Bonferroni) | VIF |
|---|---|---|---|---|
| Sex (male) | -23.29 [-36.08, -6.39] | 0.006 | 0.030 | 1.49 |
| Age (decades) | -0.76 [-4.95, 4.26] | 0.780 | 1.000 | 1.06 |
| BMI ($kg/m^2$) | 0.76 [-0.92, 2.91] | 0.387 | 1.000 | 1.54 |
| Skin tone (I-VI) | 0.49 [-3.79, 5.65] | 0.844 | 1.000 | 1.05 |
| Wrist circumference (cm) | 0.42 [-7.48, 7.70] | 0.992 | 1.000 | 2.13 |
