## Appendix B for "Out-of-Hospital Cardiac Arrest Detection Using Smartwatches: The BECA-S1 Study"

### Appendix B: False alarm rates at fixed sensitivity operating points (FROC)

| Sensitivity (%) | FAR for censoring-naive method in alarms/hour (mean [95% CI]) | FAR for censoring-corrected method in alarms/hour (mean [95% CI]) |
|---|---|---|
| **0** | 0 | 0 |
| **5** | 0 | 0 |
| **10** | 0 | 0 |
| **15** | 0 | 0 |
| **20** | 0 | 0 |
| **25** | $< 7.08 \cdot 10^{-3}$ * | 0 |
| **30** | $5.75 \cdot 10^{-3}$ $[0, 8.83 \cdot 10^{-3}]$ | 0 |
| **35** | $7.90 \cdot 10^{-3}$ $[0, 1.12 \cdot 10^{-2}]$ | 0 |
| **40** | $9.59 \cdot 10^{-3}$ $[7.28 \cdot 10^{-3}, 1.56 \cdot 10^{-2}]$ | 0 |
| **45** | $1.12 \cdot 10^{-2}$ $[8.83 \cdot 10^{-3}, 2.17 \cdot 10^{-2}]$ | 0 |
| **50** | $1.89 \cdot 10^{-2}$ $[1.12 \cdot 10^{-2}, 2.98 \cdot 10^{-2}]$ | 0 |
| **55** | $2.63 \cdot 10^{-2}$ $[1.56 \cdot 10^{-2}, 4.45 \cdot 10^{-2}]$ | 0 |
| **60** | $3.82 \cdot 10^{-2}$ $[2.36 \cdot 10^{-2}, 6.29 \cdot 10^{-2}]$ | 0 |
| **65** | $5.48 \cdot 10^{-2}$ $[3.15 \cdot 10^{-2}, 9.53 \cdot 10^{-2}]$ | 0 |
| **70** | $8.53 \cdot 10^{-2}$ $[5.11 \cdot 10^{-2}, 1.42 \cdot 10^{-1}]$ | 0 |
| **75** | $1.33 \cdot 10^{-1}$ $[8.41 \cdot 10^{-2}, 2.25 \cdot 10^{-1}]$ | 0 |
| **80** | $1.96 \cdot 10^{-1}$ $[1.29 \cdot 10^{-1}, 3.96 \cdot 10^{-1}]$ | 0 |
| **85** | $3.85 \cdot 10^{-1}$ $[1.96 \cdot 10^{-1}, 8.35 \cdot 10^{-1}]$ | $< 9.08 \cdot 10^{-3}$ * |
| **90** | $7.58 \cdot 10^{-1}$ $[3.96 \cdot 10^{-1}, 2.36]$ | $9.20 \cdot 10^{-3}$ $[0, 2.51 \cdot 10^{-2}]$ |
| **95** | $2.71$ $[1.00, 8.18]$ | $7.43 \cdot 10^{-2}$ $[1.15 \cdot 10^{-2}, 6.60 \cdot 10^{-1}]$ |
| **100** | Not attainable ** | Not attainable ** |

* The point estimate reached the floor of the evaluated false alarm rate grid; the reported bound is the upper limit of the 95% bootstrap confidence interval.

** The target sensitivity was not reached at any evaluated false alarm rate.
