## Appendix C for "Out-of-Hospital Cardiac Arrest Detection Using Smartwatches: The BECA-S1 Study"

### Appendix C: Debounce-length vs. false alarm rate and Kaplan-Meier life tables

#### C.1 False alarm vs. debounce length

| Debounce length (s) | FAR @ 60% sensitivity in alarms/hour (mean [95% CI]) | FAR @ 80% sensitivity in alarms/hour (mean [95% CI]) | FAR @ 95% sensitivity in alarms/hour (mean [95% CI]) | Folds contrib. |
|---|---|---|---|---|
| **11** | $4.16 \cdot 10^{-2}$ <br> $[2.56 \cdot 10^{-2}, 6.29 \cdot 10^{-2}]$ | $2.01 \cdot 10^{-1}$ <br> $[1.21 \cdot 10^{-1}, 3.09 \cdot 10^{-1}]$ | $3.02$ <br> $[8.59 \cdot 10^{-1}, 8.18]$ | 55/55 |
| **22** | $3.38 \cdot 10^{-2}$ <br> $[2.23 \cdot 10^{-2}, 4.64 \cdot 10^{-2}]$ | $1.57 \cdot 10^{-1}$ <br> $[8.89 \cdot 10^{-2}, 3.04 \cdot 10^{-1}]$ | $2.71$ <br> $[7.38 \cdot 10^{-1}, 7.03]$ | 55/55 |
| **33** | $2.71 \cdot 10^{-2}$ <br> $[1.89 \cdot 10^{-2}, 3.82 \cdot 10^{-2}]$ | $1.16 \cdot 10^{-1}$ <br> $[7.74 \cdot 10^{-2}, 2.41 \cdot 10^{-1}]$ | $2.08$ <br> $[6.70 \cdot 10^{-1}, 6.38]$ | 55/55 |
| **44** | $2.23 \cdot 10^{-2}$ <br> $[1.49 \cdot 10^{-2}, 3.28 \cdot 10^{-2}]$ | $1.02 \cdot 10^{-1}$ <br> $[6.65 \cdot 10^{-2}, 2.18 \cdot 10^{-1}]$ | $1.84$ <br> $[6.70 \cdot 10^{-1}, 6.74]$ | 55/55 |
| **55** | $1.74 \cdot 10^{-2}$ <br> $[1.12 \cdot 10^{-2}, 2.63 \cdot 10^{-2}]$ | $9.40 \cdot 10^{-2}$ <br> $[5.26 \cdot 10^{-2}, 2.07 \cdot 10^{-1}]$ | $2.11$ <br> $[6.08 \cdot 10^{-1}, 7.85]$ | 55/55 |
| **66** | $1.69 \cdot 10^{-2}$ <br> $[9.86 \cdot 10^{-3}, 2.26 \cdot 10^{-2}]$ | $9.01 \cdot 10^{-2}$ <br> $[4.84 \cdot 10^{-2}, 1.70 \cdot 10^{-1}]$ | $1.79$ <br> $[5.59 \cdot 10^{-1}, 7.74]$ | 55/55 |
| **77** | $1.30 \cdot 10^{-2}$ <br> $[9.20 \cdot 10^{-3}, 2.02 \cdot 10^{-2}]$ | $7.43 \cdot 10^{-2}$ <br> $[4.51 \cdot 10^{-2}, 1.57 \cdot 10^{-1}]$ | $1.56$ <br> $[5.22 \cdot 10^{-1}, 6.65]$ | 55/55 |
| **88** | $9.59 \cdot 10^{-3}$ <br> $[8.47 \cdot 10^{-3}, 1.69 \cdot 10^{-2}]$ | $6.93 \cdot 10^{-2}$ <br> $[3.82 \cdot 10^{-2}, 1.37 \cdot 10^{-1}]$ | $1.45$ <br> $[4.80 \cdot 10^{-1}, 6.65]$ | 55/55 |
| **99** | $9.33 \cdot 10^{-3}$ <br> $[7.69 \cdot 10^{-3}, 1.56 \cdot 10^{-2}]$ | $6.84 \cdot 10^{-2}$ <br> $[3.38 \cdot 10^{-2}, 1.22 \cdot 10^{-1}]$ | $1.45$ <br> $[4.24 \cdot 10^{-1}, 6.04]$ | 55/55 |
| **1010** | $8.47 \cdot 10^{-3}$ <br> $[4.61 \cdot 10^{-3}, 1.34 \cdot 10^{-2}]$ | $6.29 \cdot 10^{-2}$ <br> $[2.90 \cdot 10^{-2}, 1.04 \cdot 10^{-1}]$ | $1.28$ <br> $[3.50 \cdot 10^{-1}, 5.63]$ | 55/55 |
| **1111** | $8.47 \cdot 10^{-3}$ <br> $[0, 1.30 \cdot 10^{-2}]$ | $5.56 \cdot 10^{-2}$ <br> $[2.53 \cdot 10^{-2}, 9.40 \cdot 10^{-2}]$ | $1.15$ <br> $[3.35 \cdot 10^{-1}, 5.11]$ | 55/55 |
| **1212** | $7.80 \cdot 10^{-3}$ <br> $[0, 1.12 \cdot 10^{-2}]$ | $4.77 \cdot 10^{-2}$ <br> $[2.36 \cdot 10^{-2}, 9.66 \cdot 10^{-2}]$ | $1.16$ <br> $[2.92 \cdot 10^{-1}, 4.77]$ | 55/55 |
| **1313** | $6.88 \cdot 10^{-3}$ <br> $[0, 1.04 \cdot 10^{-2}]$ | $4.33 \cdot 10^{-2}$ <br> $[2.02 \cdot 10^{-2}, 8.53 \cdot 10^{-2}]$ | $9.59 \cdot 10^{-1}$ <br> $[2.61 \cdot 10^{-1}, 4.51]$ | 55/55 |
| **1414** | $4.61 \cdot 10^{-3}$ <br> $[0, 9.47 \cdot 10^{-3}]$ | $3.62 \cdot 10^{-2}$ <br> $[1.76 \cdot 10^{-2}, 7.23 \cdot 10^{-2}]$ | $9.73 \cdot 10^{-1}$ <br> $[2.37 \cdot 10^{-1}, 4.10]$ | 55/55 |
| **1515** | $< 8.83 \cdot 10^{-3}$ * | $3.33 \cdot 10^{-2}$ <br> $[1.56 \cdot 10^{-2}, 6.65 \cdot 10^{-2}]$ | $8.35 \cdot 10^{-1}$ <br> $[2.04 \cdot 10^{-1}, 3.77]$ | 55/55 |
| **1616** | $< 8.47 \cdot 10^{-3}$ * | $3.11 \cdot 10^{-2}$ <br> $[1.30 \cdot 10^{-2}, 6.29 \cdot 10^{-2}]$ | $7.38 \cdot 10^{-1}$ <br> $[1.90 \cdot 10^{-1}, 3.42]$ | 55/55 |
| **1717** | $< 7.90 \cdot 10^{-3}$ * | $2.23 \cdot 10^{-2}$ <br> $[1.16 \cdot 10^{-2}, 5.05 \cdot 10^{-2}]$ | $6.25 \cdot 10^{-1}$ <br> $[1.73 \cdot 10^{-1}, 3.15]$ | 55/55 |
| **1818** | $< 7.80 \cdot 10^{-3}$ * | $2.08 \cdot 10^{-2}$ <br> $[9.59 \cdot 10^{-3}, 4.58 \cdot 10^{-2}]$ | $5.75 \cdot 10^{-1}$ <br> $[1.55 \cdot 10^{-1}, 3.24]$ | 55/55 |
| **1919** | $0$ | $1.89 \cdot 10^{-2}$ <br> $[9.20 \cdot 10^{-3}, 3.82 \cdot 10^{-2}]$ | $5.15 \cdot 10^{-1}$ <br> $[1.37 \cdot 10^{-1}, 2.71]$ | 55/55 |

| | | | | |
|---|---|---|---|---|
| **2020** | $0$ | $1.67 \cdot 10^{-2}$<br>$[8.47 \cdot 10^{-3}, 3.38 \cdot 10^{-2}]$ | $4.67 \cdot 10^{-1}$<br>$[1.31 \cdot 10^{-1}, 2.46]$ | 55/55 |
| **2121** | $0$ | $1.49 \cdot 10^{-2}$<br>$[8.02 \cdot 10^{-3}, 3.28 \cdot 10^{-2}]$ | $4.42 \cdot 10^{-1}$<br>$[1.08 \cdot 10^{-1}, 2.26]$ | 55/55 |
| **2222** | $0$ | $1.45 \cdot 10^{-2}$<br>$[7.69 \cdot 10^{-3}, 2.71 \cdot 10^{-2}]$ | $3.96 \cdot 10^{-1}$<br>$[1.01 \cdot 10^{-1}, 2.11]$ | 55/55 |
| **2323** | $0$ | $9.59 \cdot 10^{-3}$<br>$[5.67 \cdot 10^{-3}, 2.29 \cdot 10^{-2}]$ | $3.75 \cdot 10^{-1}$<br>$[1.05 \cdot 10^{-1}, 2.39]$ | 54/55 |
| **2424** | $0$ | $9.46 \cdot 10^{-3}$<br>$[4.74 \cdot 10^{-3}, 2.08 \cdot 10^{-2}]$ | $3.45 \cdot 10^{-1}$<br>$[8.77 \cdot 10^{-2}, 2.23]$ | 54/55 |
| **2525** | $0$ | $9.08 \cdot 10^{-3}$<br>$[4.61 \cdot 10^{-3}, 2.26 \cdot 10^{-2}]$ | $3.85 \cdot 10^{-1}$<br>$[8.18 \cdot 10^{-2}, 2.02]$ | 53/55 |
| **2626** | $0$ | $8.71 \cdot 10^{-3}$<br>$[0, 1.94 \cdot 10^{-2}]$ | $3.45 \cdot 10^{-1}$<br>$[6.93 \cdot 10^{-2}, 2.02]$ | 52/55 |
| **2727** | $0$ | $8.71 \cdot 10^{-3}$<br>$[0, 1.94 \cdot 10^{-2}]$ | $3.59 \cdot 10^{-1}$<br>$[8.53 \cdot 10^{-2}, 1.94]$ | 50/55 |
| **2828** | $0$ | $8.71 \cdot 10^{-3}$<br>$[0, 1.92 \cdot 10^{-2}]$ | $4.36 \cdot 10^{-1}$<br>$[6.65 \cdot 10^{-2}, 1.81]$ | 49/55 |
| **2929** | $0$ | $8.71 \cdot 10^{-3}$<br>$[0, 1.97 \cdot 10^{-2}]$ | $6.16 \cdot 10^{-1}$<br>$[7.74 \cdot 10^{-2}, 2.39]$ | 42/55 |
| **3030** | $0$ | $9.20 \cdot 10^{-3}$<br>$[0, 2.23 \cdot 10^{-2}]$ | $7.80 \cdot 10^{-1}$<br>$[9.01 \cdot 10^{-2}, 2.82]$ | 38/55 |
| **3131** | $0$ | $9.46 \cdot 10^{-3}$<br>$[0, 2.23 \cdot 10^{-2}]$ | $8.47 \cdot 10^{-1}$<br>$[7.43 \cdot 10^{-2}, 2.67]$ | 36/55 |
| **3232** | $0$ | $6.25 \cdot 10^{-3}$<br>$[0, 2.23 \cdot 10^{-2}]$ | $5.29 \cdot 10^{-1}$<br>$[3.42 \cdot 10^{-2}, 2.08]$ | 32/55 |
| **3333** | $0$ | $5.83 \cdot 10^{-3}$<br>$[0, 2.26 \cdot 10^{-2}]$ | $5.37 \cdot 10^{-1}$<br>$[2.74 \cdot 10^{-2}, 1.89]$ | 29/55 |
| **3434** | $0$ | $6.25 \cdot 10^{-3}$<br>$[0, 4.04 \cdot 10^{-2}]$ | $4.67 \cdot 10^{-1}$<br>$[2.26 \cdot 10^{-2}, 1.74]$ | 25/55 |
| **3535** | $0$ | $6.25 \cdot 10^{-3}$<br>$[0, 4.51 \cdot 10^{-2}]$ | $5.99 \cdot 10^{-1}$<br>$[2.26 \cdot 10^{-2}, 2.02]$ | 24/55 |
| **3636** | $0$ | $1.12 \cdot 10^{-2}$<br>$[0, 5.71 \cdot 10^{-2}]$ | $8.71 \cdot 10^{-1}$<br>$[2.94 \cdot 10^{-2}, 1.89]$ | 20/55 |
| **3737** | $< 5.75 \cdot 10^{-3}$ * | $1.84 \cdot 10^{-2}$<br>$[0, 8.65 \cdot 10^{-2}]$ | $8.35 \cdot 10^{-1}$<br>$[3.62 \cdot 10^{-2}, 3.20]$ | 17/55 |
| **3838** | $< 5.75 \cdot 10^{-3}$ * | $6.51 \cdot 10^{-3}$<br>$[0, 4.04 \cdot 10^{-2}]$ | $3.22 \cdot 10^{-1}$<br>$[2.23 \cdot 10^{-2}, 8.83 \cdot 10^{-1}]$ | 14/55 |
| **3939** | $< 5.75 \cdot 10^{-3}$ * | $9.59 \cdot 10^{-3}$<br>$[0, 4.27 \cdot 10^{-2}]$ | $3.26 \cdot 10^{-1}$<br>$[1.94 \cdot 10^{-2}, 8.13 \cdot 10^{-1}]$ | 12/55 |
| **4040** | $< 5.75 \cdot 10^{-3}$ * | $6.25 \cdot 10^{-3}$<br>$[0, 2.86 \cdot 10^{-2}]$ | $5.71 \cdot 10^{-2}$<br>$[1.12 \cdot 10^{-2}, 7.90 \cdot 10^{-1}]$ | 11/55 |
| **4141** | $< 5.75 \cdot 10^{-3}$ * | $6.25 \cdot 10^{-3}$<br>$[0, 2.29 \cdot 10^{-2}]$ | $5.71 \cdot 10^{-2}$<br>$[1.12 \cdot 10^{-2}, 7.69 \cdot 10^{-1}]$ | 10/55 |

| | | | | |
|---|---|---|---|---|
| **4242** | $< 5.75 \cdot 10^{-3}$ * | $6.25 \cdot 10^{-3}$<br>$[0, 2.29 \cdot 10^{-2}]$ | $5.71 \cdot 10^{-2}$<br>$[9.59 \cdot 10^{-3}, 7.18 \cdot 10^{-1}]$ | 10/55 |
| **4343** | $0$ | $9.08 \cdot 10^{-3}$<br>$[0, 2.29 \cdot 10^{-2}]$ | $5.71 \cdot 10^{-2}$<br>$[1.12 \cdot 10^{-2}, 6.60 \cdot 10^{-1}]$ | 8/55 |
| **4444** | $0$ | $9.08 \cdot 10^{-3}$<br>$[0, 2.29 \cdot 10^{-2}]$ | $5.18 \cdot 10^{-2}$<br>$[9.59 \cdot 10^{-3}, 5.83 \cdot 10^{-1}]$ | 8/55 |
| **4545** | $< 1.12 \cdot 10^{-2}$ * | $1.12 \cdot 10^{-2}$<br>$[0, 3.42 \cdot 10^{-2}]$ | Not attainable ** | 6/55 |
| **4646** | $< 1.12 \cdot 10^{-2}$ * | $1.12 \cdot 10^{-2}$<br>$[0, 3.42 \cdot 10^{-2}]$ | Not attainable ** | 6/55 |
| **4747** | $< 1.15 \cdot 10^{-2}$ * | $1.12 \cdot 10^{-2}$<br>$[0, 4.04 \cdot 10^{-2}]$ | $4.04 \cdot 10^{-2}$<br>$[9.59 \cdot 10^{-3}, 4.45 \cdot 10^{-2}]$ | 4/55 |
| **4848** | $< 1.15 \cdot 10^{-2}$ * | $1.12 \cdot 10^{-2}$<br>$[0, 4.04 \cdot 10^{-2}]$ | $4.04 \cdot 10^{-2}$<br>$[0, 4.04 \cdot 10^{-2}]$ | 4/55 |
| **4949** | $< 1.15 \cdot 10^{-2}$ * | $1.12 \cdot 10^{-2}$<br>$[0, 4.04 \cdot 10^{-2}]$ | $4.04 \cdot 10^{-2}$<br>$[0, 4.04 \cdot 10^{-2}]$ | 4/55 |
| **5050** | $< 1.15 \cdot 10^{-2}$ * | $1.12 \cdot 10^{-2}$<br>$[0, 3.42 \cdot 10^{-2}]$ | $3.42 \cdot 10^{-2}$<br>$[0, 3.42 \cdot 10^{-2}]$ | 4/55 |
| **5151** | $< 1.15 \cdot 10^{-2}$ * | $1.15 \cdot 10^{-2}$<br>$[0, 2.86 \cdot 10^{-2}]$ | $2.86 \cdot 10^{-2}$<br>$[0, 3.33 \cdot 10^{-2}]$ | 3/55 |
| **5252** | $< 1.15 \cdot 10^{-2}$ * | $1.15 \cdot 10^{-2}$<br>$[0, 2.86 \cdot 10^{-2}]$ | $2.86 \cdot 10^{-2}$<br>$[0, 3.33 \cdot 10^{-2}]$ | 3/55 |
| **5353** | $< 1.15 \cdot 10^{-2}$ * | $1.15 \cdot 10^{-2}$<br>$[0, 2.86 \cdot 10^{-2}]$ | $2.86 \cdot 10^{-2}$<br>$[0, 2.86 \cdot 10^{-2}]$ | 2/55 |
| **5454** | $< 1.15 \cdot 10^{-2}$ * | $1.15 \cdot 10^{-2}$<br>$[0, 2.86 \cdot 10^{-2}]$ | $2.86 \cdot 10^{-2}$<br>$[0, 2.86 \cdot 10^{-2}]$ | 2/55 |
| **5555** | $< 1.15 \cdot 10^{-2}$ * | $1.15 \cdot 10^{-2}$<br>$[0, 2.86 \cdot 10^{-2}]$ | $2.86 \cdot 10^{-2}$<br>$[0, 2.86 \cdot 10^{-2}]$ | 2/55 |
| **5656** | $< 5.75 \cdot 10^{-3}$ * | $5.75 \cdot 10^{-3}$<br>$[0, 2.86 \cdot 10^{-2}]$ | $2.86 \cdot 10^{-2}$<br>$[0, 2.86 \cdot 10^{-2}]$ | 2/55 |
| **5757** | $< 5.75 \cdot 10^{-3}$ * | $5.75 \cdot 10^{-3}$<br>$[0, 2.86 \cdot 10^{-2}]$ | $2.86 \cdot 10^{-2}$<br>$[0, 2.86 \cdot 10^{-2}]$ | 2/55 |
| **5858** | $< 5.75 \cdot 10^{-3}$ * | $5.75 \cdot 10^{-3}$<br>$[0, 2.86 \cdot 10^{-2}]$ | $2.86 \cdot 10^{-2}$<br>$[0, 2.86 \cdot 10^{-2}]$ | 2/55 |
| **5959** | $< 5.75 \cdot 10^{-3}$ * | $5.75 \cdot 10^{-3}$<br>$[0, 2.29 \cdot 10^{-2}]$ | $2.29 \cdot 10^{-2}$<br>$[0, 2.29 \cdot 10^{-2}]$ | 2/55 |
| **6060** | $< 5.75 \cdot 10^{-3}$ * | $5.75 \cdot 10^{-3}$<br>$[0, 2.29 \cdot 10^{-2}]$ | $2.29 \cdot 10^{-2}$<br>$[0, 2.29 \cdot 10^{-2}]$ | 2/55 |

* The point estimate reached the floor of the evaluated false alarm rate grid; the reported bound is the upper limit of the 95% bootstrap confidence interval.

** The target sensitivity was not reached at any evaluated false alarm rate.

##### C.2 Kaplan-Meier life table for 60% sensitivity operating point

| Debounce (s) | At risk | Events | Censored | Survival<br>(mean [95% CI]) |
|---|---|---|---|---|
| **1** | 775 | 283 | 0 | 0.6387 [0.6296,0.6492] |
| **2** | 492 | 56 | 35 | 0.5629 [0.5425,0.5829] |
| **3** | 401 | 30 | 14 | 0.5260 [0.5027,0.5501] |
| **4** | 357 | 25 | 17 | 0.4951 [0.4644,0.5261] |
| **5** | 315 | 25 | 21 | 0.4576 [0.4179,0.4954] |
| **6** | 269 | 19 | 19 | 0.4210 [0.3770,0.4638] |
| **7** | 231 | 10 | 28 | 0.3995 [0.3536,0.4480] |
| **8** | 193 | 12 | 26 | 0.3775 [0.3298,0.4278] |
| **9** | 155 | 7 | 16 | 0.3575 [0.3079,0.4077] |
| **10** | 132 | 10 | 23 | 0.3427 [0.2922,0.3940] |
| **11** | 99 | 9 | 19 | 0.3268 [0.2732,0.3836] |
| **12** | 71 | 3 | 13 | 0.3194 [0.2650,0.3746] |
| **13** | 55 | 2 | 11 | 0.3149 [0.2620,0.3708] |
| **14** | 42 | 4 | 9 | 0.3081 [0.2528,0.3663] |
| **15** | 29 | 2 | 5 | 0.3057 [0.2507,0.3645] |
| **16** | 22 | 0 | 4 | 0.3057 [0.2507,0.3645] |
| **17** | 18 | 0 | 4 | 0.3057 [0.2507,0.3645] |
| **18** | 14 | 0 | 2 | 0.3057 [0.2507,0.3645] |
| **19** | 12 | 2 | 4 | 0.3033 [0.2480,0.3628] |
| **20** | 6 | 2 | 1 | 0.2970 [0.2397,0.3587] |
| **21** | 3 | 0 | 0 | 0.2970 [0.2397,0.3587] |
| **22** | 3 | 0 | 1 | 0.2970 [0.2397,0.3587] |
| **23** | 2 | 0 | 0 | 0.2970 [0.2397,0.3587] |
| **24** | 2 | 0 | 0 | 0.2970 [0.2397,0.3587] |
| **25** | 2 | 0 | 0 | 0.2970 [0.2397,0.3587] |
| **26** | 2 | 0 | 0 | 0.2970 [0.2397,0.3587] |
| **27** | 2 | 1 | 0 | 0.2953 [0.2375,0.3574] |
| **28** | 1 | 0 | 0 | 0.2953 [0.2375,0.3574] |
| **29** | 1 | 0 | 1 | 0.2953 [0.2375,0.3574] |
| **30** | 0 | 0 | 0 | 0.2953 [0.2375,0.3574] |
| **31** | 0 | 0 | 0 | 0.2953 [0.2375,0.3574] |
| **32** | 0 | 0 | 0 | 0.2953 [0.2375,0.3574] |
| **33** | 0 | 0 | 0 | 0.2953 [0.2375,0.3574] |

| | | | | |
|---|---|---|---|---|
| **34** | 0 | 0 | 0 | 0.2953 [0.2375,0.3574] |
| **35** | 0 | 0 | 0 | 0.2953 [0.2375,0.3574] |
| **36** | 0 | 0 | 0 | 0.2953 [0.2375,0.3574] |
| **37** | 0 | 0 | 0 | 0.2953 [0.2375,0.3574] |
| **38** | 0 | 0 | 0 | 0.2953 [0.2375,0.3574] |
| **39** | 0 | 0 | 0 | 0.2953 [0.2375,0.3574] |
| **40** | 0 | 0 | 0 | 0.2953 [0.2375,0.3574] |
| **41** | 0 | 0 | 0 | 0.2953 [0.2375,0.3574] |
| **42** | 0 | 0 | 0 | 0.2953 [0.2375,0.3574] |
| **43** | 0 | 0 | 0 | 0.2953 [0.2375,0.3574] |
| **44** | 0 | 0 | 0 | 0.2953 [0.2375,0.3574] |
| **45** | 0 | 0 | 0 | 0.2953 [0.2375,0.3574] |
| **46** | 0 | 0 | 0 | 0.2953 [0.2375,0.3574] |
| **47** | 0 | 0 | 0 | 0.2953 [0.2375,0.3574] |
| **48** | 0 | 0 | 0 | 0.2953 [0.2375,0.3574] |
| **49** | 0 | 0 | 0 | 0.2953 [0.2375,0.3574] |
| **50** | 0 | 0 | 0 | 0.2953 [0.2375,0.3574] |
| **51** | 0 | 0 | 0 | 0.2953 [0.2375,0.3574] |
| **52** | 0 | 0 | 0 | 0.2953 [0.2375,0.3574] |
| **53** | 0 | 0 | 0 | 0.2953 [0.2375,0.3574] |
| **54** | 0 | 0 | 0 | 0.2953 [0.2375,0.3574] |
| **55** | 0 | 0 | 0 | 0.2953 [0.2375,0.3574] |
| **56** | 0 | 0 | 0 | 0.2953 [0.2375,0.3574] |
| **57** | 0 | 0 | 0 | 0.2953 [0.2375,0.3574] |
| **58** | 0 | 0 | 0 | 0.2953 [0.2375,0.3574] |
| **59** | 0 | 0 | 0 | 0.2953 [0.2375,0.3574] |
| **60** | 0 | 0 | 0 | 0.2953 [0.2375,0.3574] |

#### C.3 Kaplan-Meier life table for 80% sensitivity operating point

| Debounce (s) | At risk | Events | Censored | Survival<br>(mean [95% CI]) |
|---|---|---|---|---|
| **1** | 775 | 128 | 0 | 0.8373 [0.8292,0.8453] |
| **2** | 647 | 62 | 31 | 0.7516 [0.7351,0.7677] |
| **3** | 554 | 15 | 13 | 0.7343 [0.7149,0.7527] |
| **4** | 526 | 21 | 13 | 0.7033 [0.6789,0.7272] |
| **5** | 492 | 11 | 17 | 0.6907 [0.6629,0.7176] |
| **6** | 464 | 15 | 19 | 0.6719 [0.6411,0.7022] |
| **7** | 430 | 14 | 27 | 0.6484 [0.6130,0.6848] |
| **8** | 389 | 6 | 30 | 0.6347 [0.5935,0.6744] |
| **9** | 353 | 9 | 52 | 0.6102 [0.5585,0.6559] |
| **10** | 292 | 6 | 34 | 0.6003 [0.5497,0.6474] |
| **11** | 252 | 6 | 45 | 0.5903 [0.5372,0.6393] |
| **12** | 201 | 6 | 34 | 0.5801 [0.5254,0.6321] |
| **13** | 161 | 5 | 34 | 0.5740 [0.5171,0.6293] |
| **14** | 122 | 2 | 22 | 0.5722 [0.5137,0.6287] |
| **15** | 98 | 4 | 20 | 0.5658 [0.5059,0.6249] |
| **16** | 74 | 3 | 15 | 0.5565 [0.4950,0.6160] |
| **17** | 56 | 1 | 9 | 0.5544 [0.4915,0.6152] |
| **18** | 46 | 1 | 10 | 0.5527 [0.4896,0.6144] |
| **19** | 35 | 2 | 6 | 0.5490 [0.4838,0.6115] |
| **20** | 27 | 0 | 9 | 0.5490 [0.4838,0.6115] |
| **21** | 18 | 1 | 1 | 0.5467 [0.4805,0.6105] |
| **22** | 16 | 0 | 2 | 0.5467 [0.4805,0.6105] |
| **23** | 14 | 0 | 3 | 0.5467 [0.4805,0.6105] |
| **24** | 11 | 0 | 2 | 0.5467 [0.4805,0.6105] |
| **25** | 9 | 0 | 2 | 0.5467 [0.4805,0.6105] |
| **26** | 7 | 0 | 1 | 0.5467 [0.4805,0.6105] |
| **27** | 6 | 0 | 0 | 0.5467 [0.4805,0.6105] |
| **28** | 6 | 0 | 1 | 0.5467 [0.4805,0.6105] |
| **29** | 5 | 0 | 2 | 0.5467 [0.4805,0.6105] |
| **30** | 3 | 0 | 0 | 0.5467 [0.4805,0.6105] |
| **31** | 3 | 0 | 1 | 0.5467 [0.4805,0.6105] |
| **32** | 2 | 1 | 0 | 0.5438 [0.4760,0.6096] |
| **33** | 1 | 0 | 0 | 0.5438 [0.4760,0.6096] |

| | | | | |
|---|---|---|---|---|
| **34** | 1 | 0 | 0 | 0.5438 [0.4760,0.6096] |
| **35** | 1 | 0 | 0 | 0.5438 [0.4760,0.6096] |
| **36** | 1 | 0 | 1 | 0.5438 [0.4760,0.6096] |
| **37** | 0 | 0 | 0 | 0.5438 [0.4760,0.6096] |
| **38** | 0 | 0 | 0 | 0.5438 [0.4760,0.6096] |
| **39** | 0 | 0 | 0 | 0.5438 [0.4760,0.6096] |
| **40** | 0 | 0 | 0 | 0.5438 [0.4760,0.6096] |
| **41** | 0 | 0 | 0 | 0.5438 [0.4760,0.6096] |
| **42** | 0 | 0 | 0 | 0.5438 [0.4760,0.6096] |
| **43** | 0 | 0 | 0 | 0.5438 [0.4760,0.6096] |
| **44** | 0 | 0 | 0 | 0.5438 [0.4760,0.6096] |
| **45** | 0 | 0 | 0 | 0.5438 [0.4760,0.6096] |
| **46** | 0 | 0 | 0 | 0.5438 [0.4760,0.6096] |
| **47** | 0 | 0 | 0 | 0.5438 [0.4760,0.6096] |
| **48** | 0 | 0 | 0 | 0.5438 [0.4760,0.6096] |
| **49** | 0 | 0 | 0 | 0.5438 [0.4760,0.6096] |
| **50** | 0 | 0 | 0 | 0.5438 [0.4760,0.6096] |
| **51** | 0 | 0 | 0 | 0.5438 [0.4760,0.6096] |
| **52** | 0 | 0 | 0 | 0.5438 [0.4760,0.6096] |
| **53** | 0 | 0 | 0 | 0.5438 [0.4760,0.6096] |
| **54** | 0 | 0 | 0 | 0.5438 [0.4760,0.6096] |
| **55** | 0 | 0 | 0 | 0.5438 [0.4760,0.6096] |
| **56** | 0 | 0 | 0 | 0.5438 [0.4760,0.6096] |
| **57** | 0 | 0 | 0 | 0.5438 [0.4760,0.6096] |
| **58** | 0 | 0 | 0 | 0.5438 [0.4760,0.6096] |
| **59** | 0 | 0 | 0 | 0.5438 [0.4760,0.6096] |
| **60** | 0 | 0 | 0 | 0.5438 [0.4760,0.6096] |

#### C.4 Kaplan-Meier life table for 95% sensitivity operating point

| Debounce (s) | At risk | Events | Censored | Survival<br>(mean [95% CI]) |
| --- | --- | --- | --- | --- |
| **1** | 742 | 6 | 0 | 0.9953 [0.9914,0.9985] |
| **2** | 736 | 44 | 22 | 0.9253 [0.9071,0.9404] |
| **3** | 670 | 18 | 10 | 0.8969 [0.8739,0.9183] |
| **4** | 642 | 9 | 10 | 0.8802 [0.8516,0.9054] |
| **5** | 623 | 9 | 10 | 0.8701 [0.8427,0.8951] |
| **6** | 604 | 5 | 15 | 0.8634 [0.8342,0.8898] |
| **7** | 584 | 7 | 26 | 0.8522 [0.8194,0.8825] |
| **8** | 551 | 4 | 29 | 0.8446 [0.8115,0.8752] |
| **9** | 518 | 3 | 31 | 0.8406 [0.8071,0.8724] |
| **10** | 484 | 2 | 58 | 0.8380 [0.8034,0.8704] |
| **11** | 424 | 4 | 48 | 0.8298 [0.7932,0.8645] |
| **12** | 372 | 1 | 49 | 0.8284 [0.7909,0.8636] |
| **13** | 322 | 1 | 41 | 0.8268 [0.7890,0.8617] |
| **14** | 280 | 2 | 46 | 0.8220 [0.7819,0.8592] |
| **15** | 232 | 0 | 40 | 0.8220 [0.7819,0.8592] |
| **16** | 192 | 0 | 39 | 0.8220 [0.7819,0.8592] |
| **17** | 153 | 0 | 33 | 0.8220 [0.7819,0.8592] |
| **18** | 120 | 3 | 18 | 0.8162 [0.7741,0.8548] |
| **19** | 99 | 0 | 16 | 0.8162 [0.7741,0.8548] |
| **20** | 83 | 1 | 12 | 0.8145 [0.7715,0.8541] |
| **21** | 70 | 0 | 21 | 0.8145 [0.7715,0.8541] |
| **22** | 49 | 0 | 7 | 0.8145 [0.7715,0.8541] |
| **23** | 42 | 0 | 6 | 0.8145 [0.7715,0.8541] |
| **24** | 36 | 0 | 5 | 0.8145 [0.7715,0.8541] |
| **25** | 31 | 0 | 6 | 0.8145 [0.7715,0.8541] |
| **26** | 25 | 0 | 3 | 0.8145 [0.7715,0.8541] |
| **27** | 22 | 0 | 0 | 0.8145 [0.7715,0.8541] |
| **28** | 22 | 0 | 2 | 0.8145 [0.7715,0.8541] |
| **29** | 20 | 0 | 2 | 0.8145 [0.7715,0.8541] |
| **30** | 18 | 0 | 3 | 0.8145 [0.7715,0.8541] |
| **31** | 15 | 0 | 1 | 0.8145 [0.7715,0.8541] |
| **32** | 14 | 0 | 1 | 0.8145 [0.7715,0.8541] |
| **33** | 13 | 0 | 0 | 0.8145 [0.7715,0.8541] |

| | | | | |
|---|---|---|---|---|
| **34** | 13 | 1 | 0 | 0.8094 [0.7620,0.8517] |
| **35** | 12 | 0 | 0 | 0.8094 [0.7620,0.8517] |
| **36** | 12 | 0 | 1 | 0.8094 [0.7620,0.8517] |
| **37** | 11 | 0 | 2 | 0.8094 [0.7620,0.8517] |
| **38** | 9 | 0 | 0 | 0.8094 [0.7620,0.8517] |
| **39** | 9 | 1 | 2 | 0.8073 [0.7599,0.8492] |
| **40** | 6 | 0 | 1 | 0.8073 [0.7599,0.8492] |
| **41** | 5 | 0 | 0 | 0.8073 [0.7599,0.8492] |
| **42** | 5 | 0 | 0 | 0.8073 [0.7599,0.8492] |
| **43** | 5 | 0 | 0 | 0.8073 [0.7599,0.8492] |
| **44** | 5 | 0 | 0 | 0.8073 [0.7599,0.8492] |
| **45** | 5 | 0 | 0 | 0.8073 [0.7599,0.8492] |
| **46** | 5 | 0 | 0 | 0.8073 [0.7599,0.8492] |
| **47** | 5 | 0 | 0 | 0.8073 [0.7599,0.8492] |
| **48** | 5 | 0 | 0 | 0.8073 [0.7599,0.8492] |
| **49** | 5 | 0 | 3 | 0.8073 [0.7599,0.8492] |
| **50** | 2 | 0 | 1 | 0.8073 [0.7599,0.8492] |
| **51** | 1 | 0 | 1 | 0.8073 [0.7599,0.8492] |
| **52** | 0 | 0 | 0 | 0.8073 [0.7599,0.8492] |
| **53** | 0 | 0 | 0 | 0.8073 [0.7599,0.8492] |
| **54** | 0 | 0 | 0 | 0.8073 [0.7599,0.8492] |
| **55** | 0 | 0 | 0 | 0.8073 [0.7599,0.8492] |
| **56** | 0 | 0 | 0 | 0.8073 [0.7599,0.8492] |
| **57** | 0 | 0 | 0 | 0.8073 [0.7599,0.8492] |
| **58** | 0 | 0 | 0 | 0.8073 [0.7599,0.8492] |
| **59** | 0 | 0 | 0 | 0.8073 [0.7599,0.8492] |
| **60** | 0 | 0 | 0 | 0.8073 [0.7599,0.8492] |
