## Appendix D for "Out-of-Hospital Cardiac Arrest Detection Using Smartwatches: The BECA-S1 Study"

### Appendix D: Pairwise contrasts in time-of-day analysis

| Sensitivity target | Block comparison | IRR | p (raw) | p (Bonferroni) | |
|---|---|---|---|---|---|
| **60**% | night vs morning | $4.23 \cdot 10^{-1}\ [2.47 \cdot 10^{-1}, 7.25 \cdot 10^{-1}]$ | $2.32 \cdot 10^{-3}$ | $1.39 \cdot 10^{-2}$ | * |
| **60**% | night vs afternoon | $4.76 \cdot 10^{-1}\ [2.78 \cdot 10^{-1}, 8.15 \cdot 10^{-1}]$ | $7.83 \cdot 10^{-3}$ | $4.70 \cdot 10^{-2}$ | * |
| **60**% | night vs evening | $1.28\ [7.57 \cdot 10^{-1}, 2.18]$ | $3.47 \cdot 10^{-1}$ | $1.00$ | |
| **60**% | morning vs afternoon | $1.12\ [7.74 \cdot 10^{-1}, 1.63]$ | $5.32 \cdot 10^{-1}$ | $1.00$ | |
| **60**% | morning vs evening | $3.03\ [1.91, 4.83]$ | $1.47 \cdot 10^{-5}$ | $8.84 \cdot 10^{-5}$ | * |
| **60**% | afternoon vs evening | $2.70\ [1.79, 4.07]$ | $1.17 \cdot 10^{-5}$ | $7.04 \cdot 10^{-5}$ | * |
| **80**% | night vs morning | $3.60 \cdot 10^{-1}\ [2.69 \cdot 10^{-1}, 4.82 \cdot 10^{-1}]$ | $5.00 \cdot 10^{-9}$ | $3.00 \cdot 10^{-8}$ | * |
| **80**% | night vs afternoon | $3.64 \cdot 10^{-1}\ [2.66 \cdot 10^{-1}, 5.00 \cdot 10^{-1}]$ | $4.76 \cdot 10^{-8}$ | $2.86 \cdot 10^{-7}$ | * |
| **80**% | night vs evening | $7.37 \cdot 10^{-1}\ [5.30 \cdot 10^{-1}, 1.02]$ | $6.88 \cdot 10^{-2}$ | $4.13 \cdot 10^{-1}$ | |
| **80**% | morning vs afternoon | $1.01\ [8.29 \cdot 10^{-1}, 1.24]$ | $9.03 \cdot 10^{-1}$ | $1.00$ | |
| **80**% | morning vs evening | $2.05\ [1.57, 2.66]$ | $1.37 \cdot 10^{-6}$ | $8.23 \cdot 10^{-6}$ | * |
| **80**% | afternoon vs evening | $2.02\ [1.60, 2.56]$ | $2.05 \cdot 10^{-7}$ | $1.23 \cdot 10^{-6}$ | * |
| **95**% | night vs morning | $4.71 \cdot 10^{-1}\ [3.60 \cdot 10^{-1}, 6.17 \cdot 10^{-1}]$ | $8.56 \cdot 10^{-7}$ | $5.14 \cdot 10^{-6}$ | * |
| **95**% | night vs afternoon | $4.55 \cdot 10^{-1}\ [3.48 \cdot 10^{-1}, 5.94 \cdot 10^{-1}]$ | $2.57 \cdot 10^{-7}$ | $1.54 \cdot 10^{-6}$ | * |
| **95**% | night vs evening | $7.56 \cdot 10^{-1}\ [6.12 \cdot 10^{-1}, 9.34 \cdot 10^{-1}]$ | $1.05 \cdot 10^{-2}$ | $6.30 \cdot 10^{-2}$ | |
| **95**% | morning vs afternoon | $9.65 \cdot 10^{-1}\ [8.80 \cdot 10^{-1}, 1.06]$ | $4.38 \cdot 10^{-1}$ | $1.00$ | |
| **95**% | morning vs evening | $1.60\ [1.34, 1.91]$ | $1.97 \cdot 10^{-6}$ | $1.18 \cdot 10^{-5}$ | * |
| **95**% | afternoon vs evening | $1.66\ [1.41, 1.95]$ | $6.62 \cdot 10^{-8}$ | $3.97 \cdot 10^{-7}$ | * |

* Significant contrast at $\alpha = 0.05$.
